# The Mindfulness and Self-Compassion Program for Caregivers of People with Dementia: Outcomes and Reflections from an Open Pilot

**DOI:** 10.64898/2026.12.16.26370676

**Authors:** Christine S. Ritchie, Maggie Crean, Sahana Giridharan, Aniyah Travis, Arden O’Donnell, Natalia Giraldo-Santiago, Claire Egan, Robert A. Parker, Ana-Maria Vranceanu

**Author notes:** Address correspondence to: Christine S. Ritchie, M.D., MSPH, Center for Optimal Aging and Serious Illness Research, Massachusetts General Hospital, 125 Nashua Street, 10^th^ floor, Boston, MA 02114. denotes author has moved to a new institution (Sahana Giridharan, Aniyah Travis, Arden O’Donnell).

## Abstract

**Background/Objectives:** Caregivers of people living with dementia face numerous challenges navigating the neuropsychiatric symptoms of their care recipient’s dementia. Few proven behavioral interventions focus on helping caregivers manage stress associated with neuropsychiatric symptoms.

**Methods:** We developed the Mindful and Self-Compassionate Care Program (MASC) and conducted a NIH stage 1A mixed methods open pilot trial to assess feasibility, acceptability, and credibility. A socio-economically diverse sample of caregivers experiencing stress were recruited locally and nationally to participate in six weeks group sessions led by a social worker. Caregivers learned about mindfulness, self-compassion, and behavioral management skills. We assessed feasibility and acceptability by measuring feasibility of recruitment, intervention satisfaction, adherence, and feasibility of data collection. We measured caregiver characteristics, proposed mechanisms (self-compassion, compassion, mindfulness), and outcome measures (stress, depression, quality of life, and global impression of change).

**Results:** Thirteen caregivers participated in the open pilot; eleven provided post-test data. A subset of caregivers (n = 9) participated in exit interviews. Caregivers were largely female and were life partners, adult children, or other family members. Across the sample, participation in MASC was directionally associated with improvement in outcomes (stress, depression, and quality of life; ES=.3-.6) and mechanisms (self-compassion, compassion, and mindfulness; ES=.2-.7).

**Conclusions:** Generally, caregivers found the MASC program skills, content, format and manual to be beneficial. Caregivers perceived compassion, self-compassion, and mindfulness skills as particularly helpful managing neuropsychiatry symptoms. They enjoyed the group format, which fostered the ability to share similar feelings and problem-solve with other caregivers. The intervention manual aided in reminding caregivers of the skills learned during sessions and served as a physical refresher on skills practice. Results from this open-pilot study suggest that the MASC intervention delivered by a social worker has beneficial effects for caregivers of people with dementia navigating challenges associated with this role.

## Introduction

Dementia is a highly prevalent neurocognitive disease worldwide. In the United States (US), dementia affects about 11% of Americans over age 65 years or about 6 million cases [1] and the number is projected to increase to about 14 million cases by 2060 [2]. Neuropsychiatric symptoms, such as aggression, agitation and apathy, are common among people living with dementia, ranging in prevalence from 50 to 90% over the course of the disease and often increasing as the disease progresses [3].

Caregivers of those with Alzheimer’s disease and related dementias [4], especially unpaid family members, often bear the most burden emotionally, psychologically, and physically stemming from their care recipient’s neuropsychiatric symptoms. It is estimated that 50% of caregivers report increased stress [4] and much of this stress is exacerbated by managing challenging neuropsychiatric symptoms. High levels of caregiver strain and burnout have been linked to poor health outcomes for caregivers, including depression [5] and potentially nursing home placement for care recipients [6].

Currently, few behavioral interventions exist that focus on the stress caregivers experience managing neuropsychiatric symptoms. While behavioral management skills interventions are available, they do not routinely teach emotional regulation skills needed to manage patient behaviors, or the self-compassion and compassion skills to bypass guilt and loneliness commonly experienced by caregivers when navigating neuropsychiatric symptoms.

Available mindfulness and self-compassion programs also have several practical limitations that impede potential for routine implementation and scalability. Traditional mindfulness and self-compassion programs are time-intensive (90-minute sessions, 8-12 weeks long) and often in person; many caregivers of persons with Alzheimer’s Disease and Related Dementias (ADRD) are unable to commit to attending given their caregiving responsibilities or their reticence to leave their care recipient alone.

Traditional mindfulness and self-compassion program content also is not tailored to the specific case-based scenarios of ADRD caregivers and often require an intense regimen of home practice with up to 20 minutes of practice twice per day, which often is not realistic for caregivers. Therefore, shorter programs and sessions, virtual delivery, tailored content to case-based scenarios encountered by ADRD caregivers, and incorporation of home practice within the caregiving routine are necessary to foster potential implementation and sustained skill practice.

In response to existing intervention gaps, our interdisciplinary team (psychologist, geriatrician, anthropologist, and social workers) developed a conceptual model for our proposed intervention based on the literature (Figure 1) along with proposed intervention content and skills. The intervention was informed by Jon Kabat-Zinn’s Mindfulness-Based Stress Reduction program [7], Kristin Neff’s Mindfulness Self Compassion program and Laura Gitlin’s DICE [8]. Building on this intervention content, we conducted focus groups from a diverse group of stressed caregivers to identify their specific needs and preferences, and their thoughts about the proposed intervention [9]. Based on focus groups findings, we developed the first version of the MASC manual, conducted a live video open pilot study and exit interviews. We hypothesized that MASC would show evidence of feasibility, acceptability, and credibility and signal of improvement in intervention targets and outcomes. In this paper, we discuss findings and learnings from our open pilot of MASC. This pilot study was consistent with the NIH Stage Model for Behavioral Intervention Development, Stage 1A, which focuses on manual refinement, feasibility and initial pilot testing [10].

**Figure 1.**
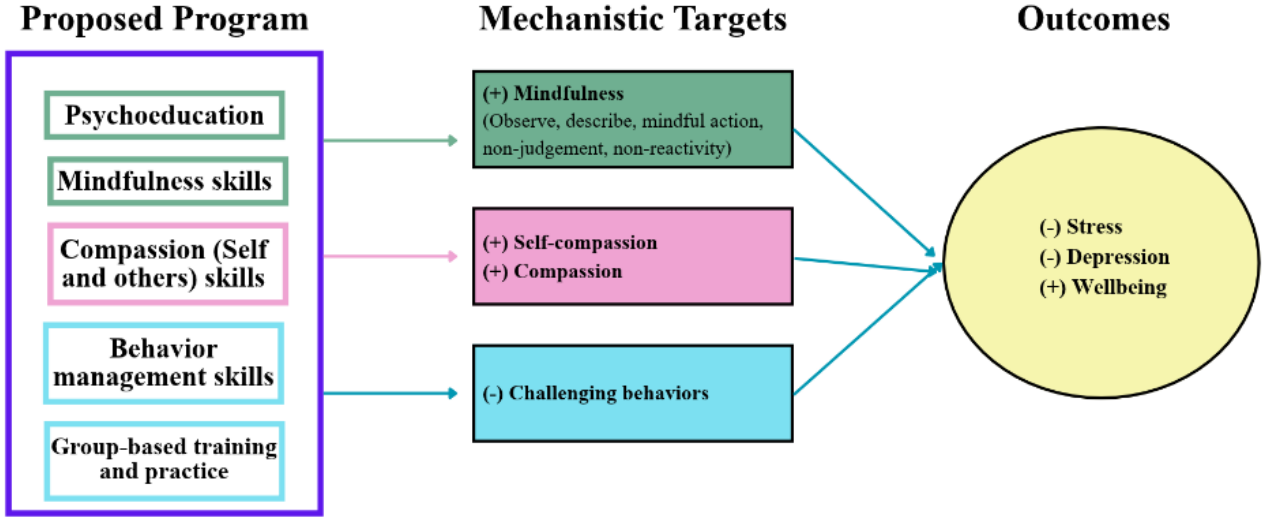
Conceptual model for the Mindfulness And Self Compassion (MASC) program, a six-week open pilot for caregivers of people living with demantia: Arrows depict theoretically informed mechanisms with quantitative support in other populations. Within MASC program skills are conceptualized to synergistically interact and improve

## Methods

### a. Overview

The MASC open-pilot provided psychoeducation, group-based training, and skills practice via Zoom to ADRD caregivers through six group sessions structured to facilitate skill uptake and integration within the caregiver experience and tasks. Our approach followed our previously published study protocol [11]. The sessions were conducted by trained social workers; the social workers’ ability to deliver the content was rated through independent review by co-investigators of recordings from all six sessions in each cohort, using a scale from 1-10 (with an average score of 10 for all sessions representing all content always delivered, and an average score of 1 representing no content delivered as intended). The open-pilot was comprised of six sessions delivered to two cohorts; cohort one consisted of six caregivers, the second cohort contained seven participants. Caregivers completing the sessions filled out post-test questionnaires and given the opportunity to complete exit interviews about their experience to inform refinement of the intervention and study protocol.

### b Recruitment, Screening, and Enrollment

Caregivers of people living with ADRD were recruited from local communities, including the Dementia Care Collaborative (DCC) program at Massachusetts General Hospital (MGH), the Massachusetts Alzheimer’s Disease Research Center (ADRC), and the Massachusetts General Brigham research posting site, and nationally, through the National Alliance of Caregiving (caregiving.org), other ADRCs, and ADRD caregiver-specific social media pages (i.e., Facebook, Instagram, and Twitter). The research team contacted eligible participants, informed them about study procedures and potential risks and benefits through the study fact sheet, and, if interested, obtained their consent. Participants received compensation upon completing the exit interview.

### c Setting and Participants

The inclusion criteria for study participation consisted of adults (ages 18+) who could read and speak fluently in English and identified themselves as an informal caregiver (e.g., family or friend of a care recipient living with dementia who provides unpaid care). To be considered eligible, caregivers must have lived with and cared for a care recipient living with dementia who experienced neuropsychiatric symptoms, and provided, on average, more than four hours per day of supervision or direct assistance in the past six months. Caregivers had to endorse stress based on a Perceived Stress Scale-4 score >= 6 [12], and report that they experienced stress from their care-recipient’s neuropsychiatric symptom(s). Exclusion criteria included a recent change in psychiatric medication use, regular use of mindfulness and meditation applications, a major illness, active cancer treatment, a Short Portable Mental Status Questionnaire (SPMSQ) [13] score of 4 or higher, no care recipient behavioral concerns, and participation in another clinical trial for caregivers.

### d Intervention

Each MASC session lasted approximately 60 minutes and included review of prior session material, review of home practice, education, in-session skill practice, review of goals, problem solving application of skills to individual caregiver scenarios.

### e Outcome measures

#### Feasibility and fidelity markers

For the present study, our primary outcomes included feasibility and acceptability, assessed with four metrics: (a) feasibility of recruitment, (b) intervention satisfaction, (c) adherence, and (d) feasibility of data collection. We assessed feasibility of recruitment through tracking the number of caregivers who responded to our recruitment efforts (e.g., flyer (QR Code), email, website, or direct clinical contact). We assessed intervention satisfaction through the Client Satisfaction Questionnaire (CSQ-3) [14]. We assessed adherence by measuring the proportion of caregivers who completed weekly home practice and the proportion of caregivers who attended group sessions. Finally, we assessed feasibility of data collection by calculating the proportion of caregivers completing the study questionnaires and the proportion of quantitative measures missing within the questionnaires. Fidelity was rated using a checklist for key intervention elements, consistent with guidelines from the NIH Behavioral Health Consortium [15].

#### Caregiver characteristics, mechanistic targets and outcome measures

We measured caregiver characteristics by assessing caregiver’s age, gender, biological sex, race/ethnicity, educational level, employment status, occupation, income, marital status, duration of caregiving, and the number of hours of caregiving per week. We also asked caregivers about comorbid medical conditions, history of depression, anxiety or other mental health conditions, and current psychotropic medications (when applicable).

We assessed mechanistic targets of self-compassion, compassion, self-efficacy and mindfulness using the Self-Compassion Scale-Short Form (SCS) [16], the Compassion Scale (CS) [17], the Revised Scale for Caregiving Self-Efficacy [39], and the Applied Mindfulness Process Scale (AMPS) [18].

We measured stress, depression, quality of life, and global impression of change using the Perceived Stress Scale-10, the Center for Epidemiological Studies – Depression Scale (CES-D) [19], the World Health Organization-Five Well-Being Index (WHO-D) [20], and the Modified Patient Global Impression of Change (MPGI) [21] respectively.

### f Exit Interviews

The research team conducted semi-structured exit interviews via live video for 30 minutes to caregivers who completed the open pilot and were willing to provide detailed feedback on the MASC intervention components. We used the interviews to get in-depth information on feasibility/acceptability and program experiences. Interview questions assessed skill uptake, engagement, barriers and facilitators to participation, and suggestions for program improvement, with particular attention to mindfulness practices, behavior management, and home practice adherence. A clinical research coordinator conducted the interview and recorded them via Zoom, and transcribed the recording using Landmark Associates

### g Ethics

This study was approved by the Mass General Brigham IRB (protocol number 2023P001130). Participants provided their verbal informed consent at the time of enrollment, and were provided the opportunity to opt out of the research at any time throughout the study. Study materials only identified participants by study ID, visit number, and visit date. Participant recordings were immediately de-identified and stored in a secure format. Recordings were deleted from the recording device. Participants received $20 for baseline data collection at enrollment, and $40 at the completion of the intervention for their exit interview, for a total of up to $60.

### Statistical Analysis

Our hypothesis for MASC was that it would show evidence of feasibility, acceptability, credibility, and fidelity. Feasibility of recruitment and retention was assessed using proportions. Satisfaction was assessed with proportions of scores over the midpoint of the Client Satisfaction questionnaire. We explored pre-post changes in our intervention targets and outcomes using paired t-tests and explored correlations between change scores in targets and outcomes. For all outcomes we report 95% confidence intervals.

We analyzed the exit interviews using an integrated qualitative approach combining Rapid Data Analysis (RDA) [22]; and the Framework Method [23]. Interviews were professionally transcribed (Landmark Associates), verified for accuracy, and reviewed by the research team for familiarization. We began with a structured rapid analytic process to identify preliminary domains aligned with the exit interview guide (e.g., perception of program content and skills, barriers and facilitators to skills practice and session attendance, and recommendations for program improvement). These domains reflected key areas of interest from the pilot evaluation. A trained clinical research coordinator conducted an initial round of broad coding to organize data into these predefined domains while noting any data that did not fit within them. These domains were then used to construct an initial analytic framework and matrix consistent with the Framework Method. Using this structured framework, three trained team members independently conducted focused coding to refine categories within each domain and identify subthemes.

Although the analysis was primarily deductive and guided by predefined domains, coders introduced new codes when participant feedback extended beyond the original framework. The team iteratively refined the codebook through regular meetings to compare coding, adjudicate discrepancies, and clarify definitions. After consensus on the codebook was achieved, two team members independently applied the finalized codebook across all transcripts, meeting to resolve discrepancies and ensure consistent application. Illustrative quotations were selected to represent each domain and subtheme and were incorporated into the analytic matrix to demonstrate alignment between the data and interpretations. The final domains and subthemes were reviewed and agreed upon by the full research team.

## Results

Overall, 72 caregivers were screened and13 caregivers participated in the open pilot and 11 provided completed post-test data. Nine caregivers completed exit interviews. Socio-demographic characteristics are shown in Table 1. A CONSORT participant flow diagram detailing screening, eligibility, enrollment, and attrition is shown in Figure 2.

**Figure 2.**
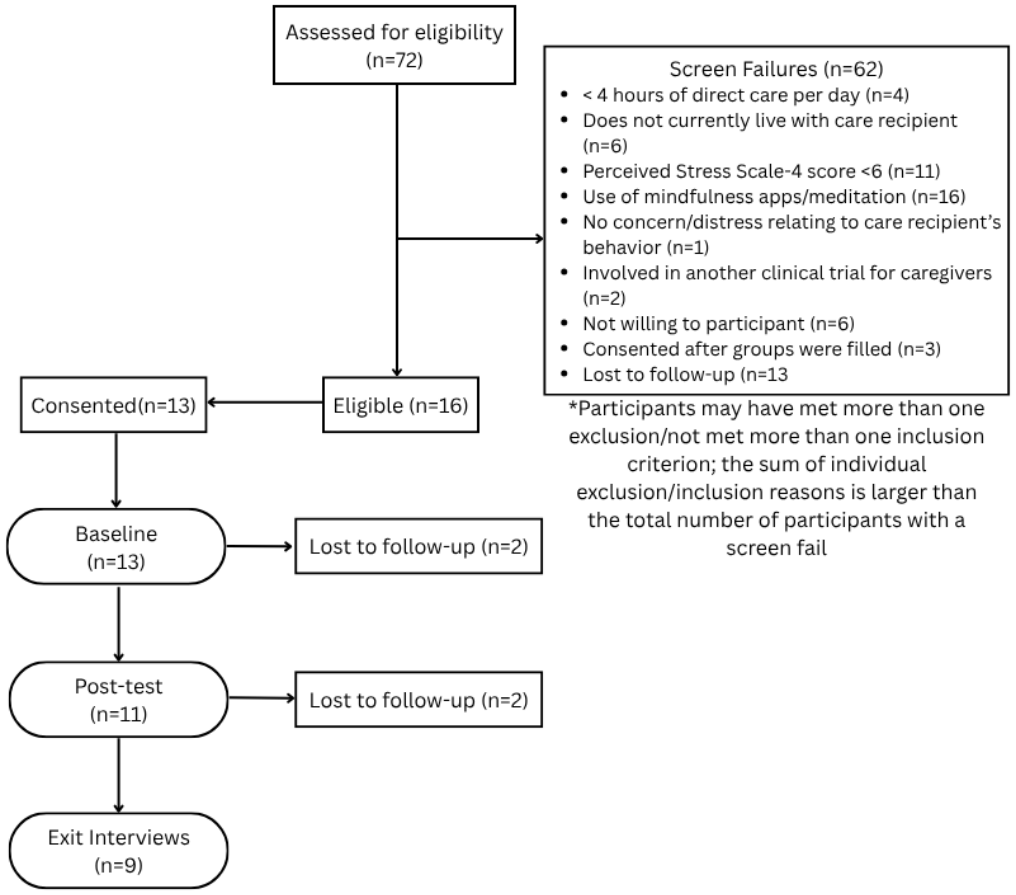
CONSORT participant flow diagram detailing screening, eligibility, enrollment, and attrition.

**Table 1.** Baseline Participant Characteristics for the Mindfulness And Self Compassion (MASC) program, a six-week open pilot for caregivers of people living with dementia

| **Demographic Characteristics** |  |
|---|---|
| **Age**, years | 62.38 (14.2) |
| **Sex**, female | 11 (84.6) |
| **Race** |  |
| White | 10 (76.9) |
| Black/African American | 2 (15.4) |
| Asian | 1 (7.7) |
| **Ethnicity**, Hispanic or Latino/a | 1 (7.7) |
| **Education** |  |
| Some college | 2 (15.4) |
| Associate’s | 1 (7.7) |
| Trade/Vocational Training | 2 (15.4) |
| Bachelor’s Degree or higher | 8 (61.5) |
| **Annual household income** |  |
| Less than \$50,000 | 5 (38.46) |
| \$50,000 - \$100,000 | 3 (23.08) |
| \$100,000-\$200,000 | 3 (23.08) |
| Prefer not to answer | 2 (15.38) |
| **Marital Status** |  |
| Married | 8 (61.54) |
| Divorced | 1 (7.69) |
| Separated | 1 (7.69) |
| Never Married | 2 (15.38) |
| Member of unmarried couple | 1 (7.69) |
| **Caregiving Characteristics** |  |
| **Relationship to Care Recipient** |  |
| Child | 3 (23.08) |
| Parent | 1 (7.69) |
| Grandchild | 1 (7.69) |
| Life partner | 3 (23.08) |
| Son/Daughter-In-Law | 2 (15.38) |
| Spouse | 3 (23.08) |

Participants had a mean age of 62.38 (SD = 14.15). The majority were White (N = 10; 76.92%), female (N = 11; 84.62%), and reported a graduate or professional degree level of education (N = 8; 61.54%). Household income varied with over a quarter (38.46%) falling in the lowest income bracket (under $50,000). A small proportion (15.38%) preferred not to disclose their income. Caregivers were all family members, mostly children, life partners and spouses of their care recipients. At baseline caregivers reported high levels of stress (M = 21.6; SD = 7.1). Feasibility outcomes are shown in Table 2 and with the exception of completion of weekly home practice, suggested feasibility and adherence.

**Table 2.** Open Pilot Feasibility for the Mindfulness And Self Compassion (MASC) program, a six-week open pilot for caregivers of people living with dementia.

| **Feasibility marker** | **Description** | **Observed:** |
|---|---|---|
| ***Acceptability*** |  |  |
| Feasibility of recruitment | Eligible participants who enrolled | 13/16 (81.25%) |
| Intervention satisfaction | Participants with CSQ-3 ≥9 in post-test(scale midpoint) | 8/11 (73%) |
| ***Adherence*** |  |  |
| ***Adherence to home practice*** | Participants who completed weekly home practice (average of participants over 5 weeks) | 7.8/12 (65%) |
| ***Adherence to treatment*** | Participants who attend session | 12/13 (92%) |
| ***Data Collection*** |  |  |
| Assessment completion | Participants who completed study questionnaires with less than 25% missing | Baseline: 13/13 (100%)<br>Post-test: 11/13 (84.6%) |
| ***Therapist fidelity*** | Therapist’s ability to deliver the content of each session (total of 60 sessions across groups, each session was rated for fidelity) | 55/60 (92%) |

**Table 3.** Preliminary Outcomes for the Mindfulness And Self Compassion (MASC) program, a six-week open pilot for caregivers of people living with dementia.

| **Variable** | **Baseline**<br>Group mean (SD) | **Post**<br>Group mean (SD) | **Post-Pre Change\***<br>Mean (95% CI) | ***P*** | **Cohen’s *d*** |
|---|---|---|---|---|---|
| Perceived Stress (PSS-10) | 21.62 (7.07) | 16.91 (4.44) | -5.00 (-9.17, -0.83) | 0.02 | -0.80 |
| Depression (CES-D) | 22.15 (13.08) | 16.00 (9.27) | -7.27 (-14.45, -0.09) | 0.05 | -0.68 |
| Caregiver Well-Being (WHO-5%) | 12.23 (4.25) | 15.00 (4.27) | 2.56 (-4.30, 24.73) | 0.14 | 0.54 |
| Mindfulness Skills (AMPS) | 34.54 (7.92) | 38.00 (10.44) | 4.00 (-1.52, 9.52) | 0.14 | 0.52 |
| Compassion Scale (CS) | 4.23 (0.52) | 4.16 (0.59) | -0.01 (-0.30, 0.29) | 0.96 | -0.02 |
| Self-Compassion Scale (SCS) | 3.06 (0.70) | 3.35 (0.70) | 0.24 (-0.13, 0.62) | 0.18 | 0.46 |
| Caregiver Self-Efficacy (RSCSE) [24] | 56.85 (12.99) | 58.33 (15.72) | 3.11 (-7.30, 13.53) | 0.51 | 0.23 |
| Distress from Neuropsychiatric symptoms [25] | 17.54 (10.32) | 15.55 (7.92) | -3.73 (-10.45, 2.99) | 0.24 | -0.37 |

\*Post-Pre results were missing results from 3 participants

Participation in MASC was directionally associated with improvements in caregiver outcomes, including stress, depression, and quality of life as well as in proposed mechanistic targets of self-compassion, compassion, and mindfulness. Analyses indicated pre- to post-intervention reductions in perceived stress (t(10) = −2.67, p = 0.02; d = −0.80, 95% CI = −9.17, −0.83) and depressive symptoms (t(10) = −2.26, p = 0.05; d = −0.68, 95% CI = −14.45, −0.09). Directional, but non-significant, improvements were also observed in caregiver’s well-being, mindfulness skills, self-compassion, caregiver self-efficacy, and distress related to care recipients’ neuropsychiatric symptoms.

### Perceptions of Program Content and Skills

In exit interviews, caregivers described the MASC program as relevant to the neuropsychiatric symptoms they were trying to navigate and supported greater self-awareness and emotional regulation when responding to these symptoms (n = 6). Caregivers cited mindfulness and self-compassion skills as valuable for recognizing internal reactions and interrupting habitual, emotionally driven responses (n = 6). As one caregiver explained, the program helped them notice their responses *“before you react the wrong way… the information was definitely helpful for self-awareness… knowing your triggers and being able to catch it before it gets out of hand, before you react the wrong way.”*

Caregivers observed that the skills supported reflection after difficult interactions with care recipients (n = 4). Several participants noted that it was challenging to apply skills during acute moments of stress, but that the practices were helpful for processing experiences retrospectively and reducing self-criticism (n = 3). The challenges caregivers described in navigating neuropsychiatric symptoms in real time may have explained the modest changes seen in compassion and self-compassion skills.

### Application of Skills Across Caregiving Contexts

Caregivers varied in how readily they were able to integrate mindfulness and self-compassion skills into daily caregiving routines. Caregivers who had prior exposure to similar practices said they found new ways to apply familiar tools, and said the intervention validated and reframed current coping strategies (n = 5): *“Having permission to use tools that I already had in a different way was the most helpful thing.”* In contrast, caregivers without prior experience described greater difficulty prioritizing themselves and using skills during stressful interactions, particularly when caregiving demands escalated quickly (n = 2). These caregivers discussed difficulties of slowing down in the midst of an emotionally charged encounter and felt that caregiving interactions often unfolded too rapidly to allow deliberate skill use. Part of these challenges may have been exacerbated by the relatively low engagement with home skills practice (25%) by caregivers.

Caregivers also reflected on how the applicability of skills varied depending on caregiving stage. Several participants suggested that mindfulness and self-compassion strategies may be particularly beneficial earlier in the caregiving journey, before stress patterns and emotional responses have become deeply entrenched (n = 4): *“I think this is a really good program for the average first-time caregiver early in their journey.”*

### Perceptions of Program Format and Group Delivery

Caregivers like the group-based, virtual format (n = 6). They valued the opportunity to connect with others navigating similar challenges and described the group as a space for shared problem-solving and normalization. One participant highlighted the importance of learning through others’ experiences: *“Seeing how other people learn or do was really helpful… being able to work that out in a group setting was helpful.”* One participant expressed discomfort with group sharing or preferred more pragmatic, solution-focused support: *“I’m not big on commiserating. I’m just like, get me more help.”*

### Study Manual and Skill Reinforcement

Caregivers consistently described the study manual as a useful adjunct to the sessions. They found the visual elements, including diagrams and brief summaries of skills, to be particularly helpful for reinforcing learning and supporting recall between sessions (n = 6). One participant described the manual as: *“Very information dense in a good way… a handy tool for me to refer back to in my own spare time.”* Others emphasized the manual’s role as a midweek refresher, especially when caregiving demands made regular practice difficult (n = 9).

### Barriers and Facilitators to Skill Practice and Attendance

Participants identified several facilitators that supported engagement and skill use, most notably email and text reminders from the research team (n = 6). These reminders were described as helpful prompts to re-engage with the material amid competing demands: *“Sometimes I would forget, and then I would see your email, and I’d be like, ‘Oh, I better do this.’”* Common barriers to skills practice included time constraints, emotional fatigue, and the unpredictable nature of caregiving. The scheduling of the sessions in the evening posed challenges for some working caregivers, particularly when caregiving responsibilities intensified later in the day (n = 3): *“Getting out of work at 5:00 and commutes… for working people, that’s really tough.”* One caregiver reported that being an employed caregiver increased their challenges in group participation, which may have also resulted in limited time and capacity for consistent home practice. Caregivers also noted that their own personal history and emotional vulnerability influenced their comfort with self-compassion practices (n = 3). One participant reflected on how early life experiences shaped their relationship with compassion-based skills, highlighting the potential value of acknowledging life experiences as part of skills building.

### Recommendations for Program Improvement

Caregivers offered thoughtful suggestions for refining the intervention. Multiple caregivers recommended incorporating nuanced framing, particularly within self-compassion content, to acknowledge the emotional complexity of caregiving (n = 2. Others expressed interest in opportunities for continued peer connection beyond the formal program (n = 1): *“I would love to connect with those people again.”*

## Discussion

This mixed-methods open pilot aligned with NIH Stage 1a behavioral intervention development evaluated the feasibility, acceptability, and preliminary indicators of impact of the Mindfulness and Self-Compassionate Care (MASC) intervention for caregivers of people living with dementia who experience stress related to neuropsychiatric symptoms. Findings from our study overall demonstrated feasibility—our quantitative feasibility metrics demonstrated strong recruitment, retention, and session attendance, supporting the value of a 6-session virtually delivered group intervention for dementia caregivers.

Participation in MASC was associated with favorable trends in caregiver stress, depression, and quality of life, as well as enhancements in key mechanistic targets such as self-compassion, compassion, and mindfulness. Although this feasibility pilot was not powered to detect statistically significant effects across all outcomes, outcomes are encouraging and suggested that this social work delivered program has promise. The preliminary effects of this feasibility study build on the existing evidence showing strong effects of multicomponent psychoeducational interventions and mindfulness-based training improving caregiver’s quality of life, reducing stress and burden [26].

Adherence to home practice was low. This could be explained by some of the economic disadvantage seen in part of our study sample and findings from qualitative interviews. Socioeconomically disadvantaged caregivers tend to have many competing roles and socioeconomic stressors (i.e., lack of social support and available time for respite) that may interfere with participation in behavioral interventions [27,28].

Qualitative findings offered insights on how caregivers experienced and applied mindfulness and self-compassion skills particularly in the context of neuropsychiatric symptoms. Caregivers described some of the benefits of the sessions, including increased self-awareness, emotional regulation, and reduced self-criticism. Perceived benefits may explain some of the observed improvements in stress. Qualitative input also offered deeper understanding into variability in skill uptake, challenges with in-the-heat-of-the-moment application of skills, and barriers to skills practice, which may explain the heterogeneous quantitative effects observed.

Exit interview data provided insight into how these mechanisms operated in practice. Caregivers reported that mindfulness and self-compassion skills helped them recognize emotional triggers, reduced reactive responses, and facilitated reflection after a neuropsychiatric symptom occurred. Caregivers stated these skills helped them relate differently to their own distress while navigating difficult symptoms and behaviors. Caregivers further noted that prior experience with mindfulness-based practices and illness stage may have influenced their ability to integrate the skills, suggesting that individuals earlier in the caregiving trajectory or with prior exposure to similar practices may be particularly well positioned to benefit from MASC. Group connection and the study manual were perceived as important facilitators of engagement and skill reinforcement. As noted above, lower adherence to formal home practice was observed quantitatively and echoed qualitatively; caregivers identified time constraints, emotional fatigue, and competing caregiving demands as key barriers. Caregivers did note that reminders from the study team were helpful prompts.

These mixed-methods findings informed iterative refinements to the MASC intervention, including increased emphasis on flexible, in-the-moment skills application and enhanced problem-solving during sessions. Based on caregiver feedback, the research team increased in-session focus on discussing the importance of home practice, checking in each session about home practice, and engaging in problem-solving for identified barriers in each session.

Based on feedback from participants about the challenges of using mindfulness as a new skill for them, we integrated more experiential skills training in session, checked in about mindfulness practices in each session, normalized socio-economic challenges, and worked with caregivers to ensure they were applying mindfulness to their day-to-day experiences (i.e., caregiving). These adaptations may be particularly important when engaging caregivers from underrepresented communities in mindfulness-based interventions [29], who represented 30.76% of our sample.

This study has several strengths, including its mixed-methods design, theory-driven intervention, and focus on a caregiver population experiencing stress from neuropsychiatric symptoms. Limitations include features common in an open pilot--a small sample size, lack of a control group, and relative homogeneity of participants, which limits generalizability. Nonetheless, the integration of quantitative and qualitative data provides a nuanced understanding of early signals of benefit and practical considerations for future testing.

## Conclusion

This mixed-methods open pilot suggests that MASC is a feasible and acceptable intervention with promising preliminary benefits for caregivers of people living with dementia. By integrating quantitative outcomes with qualitative caregiver experiences, this study advances understanding of how mindfulness and self-compassion interventions may support caregivers in managing stress related to neuropsychiatric symptoms and establishes a strong foundation for subsequent efficacy and implementation research. Before this intervention is ready for an efficacy trial, it needs to be further optimized and tested in a pilot randomized controlled trial.

Taken together, these findings indicate that MASC is ready for the next stage of intervention development, with further optimization and pilot randomized testing needed to prepare for a fully powered efficacy trial.

## Data Availability

The datasets generated or analyzed during this study are available from the corresponding author on reasonable request.

## Acknowledgements

We would like to thank the caregivers who guided us in this work.

## Statements and Declarations

### Authors’ Contributions

Conceptualization: CSR (lead), AMV

Data curation: CSR (lead), MC (supporting), SG, AT, RAP, AMV

Formal analysis: MC (supporting), SG, AT. CE, RAP

Funding Acquisition: CSR (lead), AMV

Investigation: CSR (lead), AO, NGS, RAP, AMV

Methodology: CSR (lead), RAP, AMV

Project administration: CSR (lead), MC (supporting), SG, AT, AMV

Resources: CSR (lead), AMV

Supervision: CSR (lead), AMV

Validation: CSR (lead), RAP, AMV

Visualization: CSR (lead), AMV

Writing – original draft: CSR (lead), MC (supporting), SG, AT, AO, NGS, AMV

Writing – review & editing: CSR (lead), MC (supporting), SG, AT, AO, NGS, CE, RAP, AMV

### Consent for Publication

Participants provided consent for publication of data.

### Declaration of Conflicting Interest

We have no conflict of interest to declare.

### Funding

This work was supported by the National Institute on Aging [R01 AG078204].

### AI Disclosure

We confirm that no generative AI was used with the exception of using AI for grammar and sentence structure refinement (using Microsoft Copilot).

## Abbreviations

ADRD: Alzheimer’s Disease and Related Dementias
MASC: Mindfulness and Self-Compassionate Care Program

## Notes

### Competing Interest Statement

The authors have declared no competing interest.

### Clinical Trial

NCT05847153

### Author Declarations

This study was approved by the Mass General Brigham IRB (protocol number 2023P001130).

